# Leveraging Electronic Health Data to Map West Nile Neuroinvasive Disease Risk in Maryland and Washington DC

**DOI:** 10.64898/2026.12.09.26369998

**Authors:** Seth D. Judson, Nicole Stephan, Patrick Biché, Paul G. Auwaerter, David W. Dowdy

## Abstract

West Nile virus (WNV) is a mosquito-transmitted virus that can cause West Nile neuroinvasive disease (WNND), a highly morbid condition. Identifying communities at greatest risk for WNND could support targeted interventions. While spatial predictions for WNND have been created, these are often at coarse spatial resolution and rarely at the level representing the human-animal-environmental interface. Using granular electronic health record (EHR) data, high-resolution eco-epidemiological covariates, and ecological niche modeling, we predict areas at increased risk for WNND in Maryland and Washington, DC at a 1 km^2^ resolution. We also compare the performance of three methods to adjust for healthcare surveillance bias. Our findings show that high-resolution EHR and eco-epidemiological data predict spatial risk for WNND, which could inform local preventive measures.

## Introduction

Since first emerging in the United States (US) in 1999, West Nile virus (WNV) is now the most common pathogen transmitted by mosquitoes throughout the continent [1]. Preventive measures are critical for mitigating disease since there are no vaccines or treatments for WNV infection among humans [2]. Less than 1% of WNV infections progress to West Nile neuroinvasive disease (WNND), which can cause significant neurologic impairment and mortality. Decreasing the number of WNND cases is a priority of the US’s National Strategy for Vector-borne Diseases [1]. Understanding where and when WNND risk is greatest could improve clinician diagnostic awareness, patient personal protective behaviors, and local vector-control strategies [2–4].

Risk for vector-borne diseases is a function of hazard, exposure, and disease vulnerability [5]. For WNV, this consists of vector/reservoir host presence, human-vector contact, and demographics/co-morbidities. However, existing spatiotemporal analyses of WNV and WNND risk in the US have had limited granular data across each of these domains. Additionally, most predictive models have been made at the county level or higher and are limited to certain geographic areas [6,7]. County-level analyses can mask patterns at finer scales, and covariates have varying importance at different scales [8,9]. Moreover, while county-level analyses may be useful for state-level public health decision-making, local analyses would be more useful for local clinician awareness, patient education, and vector control [10].

Many risk maps for WNV rely on public health surveillance data, which are often not available at high spatiotemporal resolution [8]. Electronic health record (EHR) data can provide the opportunity for more granular assessments of patient-level WNV risk and are increasingly being collected in real-time [3,11,12]. Likewise, new data based on remote sensing of variables such as climate and population can be leveraged to link eco-epidemiology at finer spatial scale [4]. Therefore, the goal of this study was to use fine scale EHR and covariate data to assess WNV risk in Maryland and Washington DC, leveraging a cohort of patients with WNND from the Johns Hopkins Healthcare System (JHHS).

## Materials and Methods

### West Nile neuroinvasive disease cases

The cohort of JHHS patients with WNV from 2013-2024 was obtained as previously described [3]. The location of each case was determined based on the coordinates of the reported primary residential address. These coordinates were then anonymized at a one-kilometer scale, matching the spatial resolution of our covariates and another high-resolution WNV study in Orange County, California [13]. Anonymization was achieved by assigning the coordinates to the centroid of the corresponding 1 km raster cell, using the sf and terra R packages. All analyses were done in R version 4.5.2.

The temporal distribution of cases was determined based on the epidemiological week of WNV diagnostic specimen collection (Figure S1). The cohort case counts were compared to annual WNV data from the CDC ArboNET platform [14]. ArboNET is part of a passive surveillance system where state health departments report WNV cases to the CDC. Since 2024 Maryland reports WNV cases to ArboNET only at the state-level.

### Model framework

The primary study outcome was the risk of WNND occurrence. Since the majority of cases in the cohort were diagnosed with WNND and milder disease cases (West Nile fever) are under-ascertained [3], we included only WNND cases in our models. Using an ecological niche modeling (ENM) framework, we modeled WNND occurrence based on function of covariates representing hazard, exposure, and vulnerability.

To select covariates for the model, we reviewed the regional eco-epidemiology of WNV. In the mid-Atlantic and northeastern US, WNV is transmitted predominantly via *Culex pipiens* and *Cx. restuans* mosquitoes with passerine birds acting as reservoir hosts, especially American robins (*Turdus migratorius*) [15,16]. West Nile virus is known to be a climate-sensitive pathogen with transmission peaking in temperate conditions [17,18]. *Cx. pipiens* and *Cx. restuans* breed in standing water (such as storm drains and artificial containers), and precipitation patterns can influence their breeding and activity [15].

Human exposure to mosquito vectors is influenced by behavior and landscape features, which may vary by region. For instance, unused swimming pools and low income neighborhoods were identified as risk factors for WNV in California [13], while urbanization was identified as a risk factor for WNV incidence in the northeastern US [19]. Meanwhile, vulnerability for WNND is associated with older age (especially >60), male sex, and certain co-morbidities (i.e. cerebrovascular disease, chronic kidney disease, and immunosuppression) [11].

Based on this information and a conceptual framework (Figure S2), we identified measured ecological variables having known potential associations with exposure to WNV in Maryland/DC. These covariates included: bird reservoir host abundance (relative abundance of American robins), elevation, bioclimatic variables (temperature, precipitation), normalized difference vegetation index (NDVI), normalized difference water index (NDWI), impervious surface ratio (ISR), built-up surface area, and population density (age 60 and older) (Table S1). Granular mosquito data in the region were unavailable and not included in the model. Covariates were selected using a correlation matrix and stepped pairwise selection using the caret package in R (Appendix).

To create our ENMs, we used a Maximum entropy (Maxent) algorithm via the ENMEval R package. Prior to model development, we split our data into 80% training (2013-2022) and 20% out-of-sample testing (2023-2024). Among the 65 WNND cases, there were 61 unique occurrence locations (48 for training and 13 for testing). We used a four-fold hierarchical checkerboard to split the training data for cross-validation (Table S2). We tuned hyperparameters using a grid search and selected the best-performing model based on the Continuous Boyce Index (CBI) and 10^th^ percentile omission rate (OR10).

We also compared three different healthcare surveillance bias correction strategies (Table S3). First, we performed background sampling weighted by the kernel density estimate (KDE) of WNND occurrences. Second, we conducted background sampling weighted by inverse distance from JHHS hospitals. Third, we included travel time to the nearest healthcare facility as a predictor in the model and then set this value to zero in the final spatial prediction.

## Results

There were 80 WNV cases in the 2013-2024 JHHS cohort that resided in Maryland/DC, and 65 (81%) of these had WNND. In comparison, 144 WNND cases in Maryland/DC were reported via ArboNET from 2013-2024. Therefore, the JHHS WNND cohort represented approximately 45% (65/144) of reported WNND cases in the study region.

Among the cohort cases, 95% occurred from epidemiological weeks 29-45 (July-November), peaking at week 39 (mid-September) (Figure S1). Clustering among WNND cases was strongest at 18.8 km (Figure S3), and there were two primary foci near Baltimore and DC (Figure S4).

Figure 1 shows the final covariates that were retained in the covariate selection and modeling process. This included temperature seasonality, annual precipitation, population density (age 60 and older), American robin abundance, and NDWI. The weighted background sampling methods for healthcare bias correction had better test predictive performance (test CBI 0.81 vs 0.68, Table S4).

**Figure 1.**
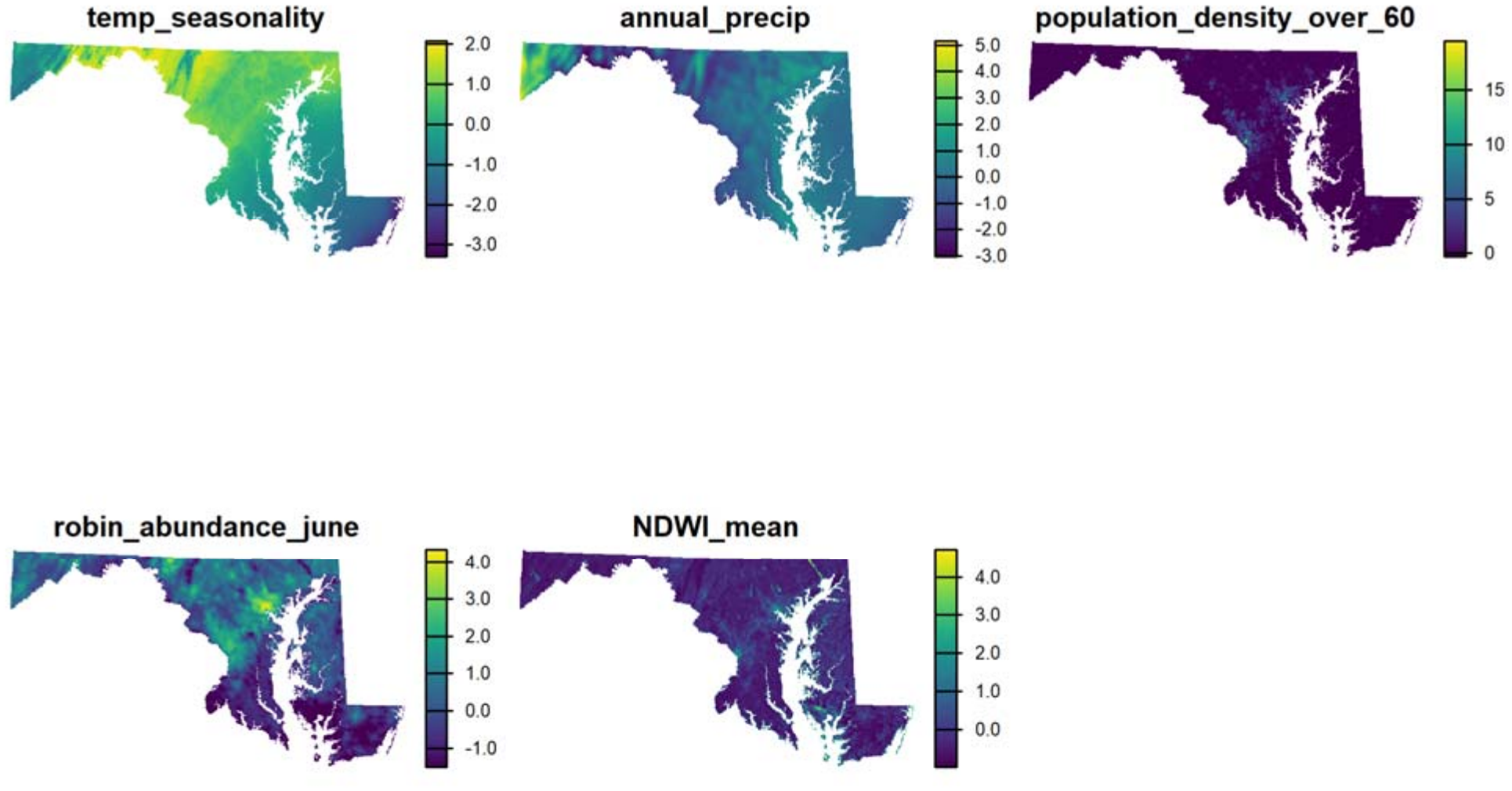
Spatial covariates used to model West Nile neuroinvasive disease risk. The maps depict the standardized spatial covariates included in the models of West Nile neuroinvasive disease. These covariates included temperature seasonality, annual precipitation, population density (age 60 and older), American robin abundance (June median), and normalized difference water index (NDWI). The color scale values depict standard deviations above or below the mean of the study area. Alt text: A five panel figure showing maps of the main covariates included in the model

Figure 2 shows the continuous and categorical ENM output of the optimal model. Overall risk for WNND occurrence was positively associated with greater relative American robin abundance, higher population density (age 60 and older), higher NDWI, and lower annual precipitation (Figure S6). American robin abundance had the highest permutation importance, followed by population density (Table S5).

**Figure 2.**
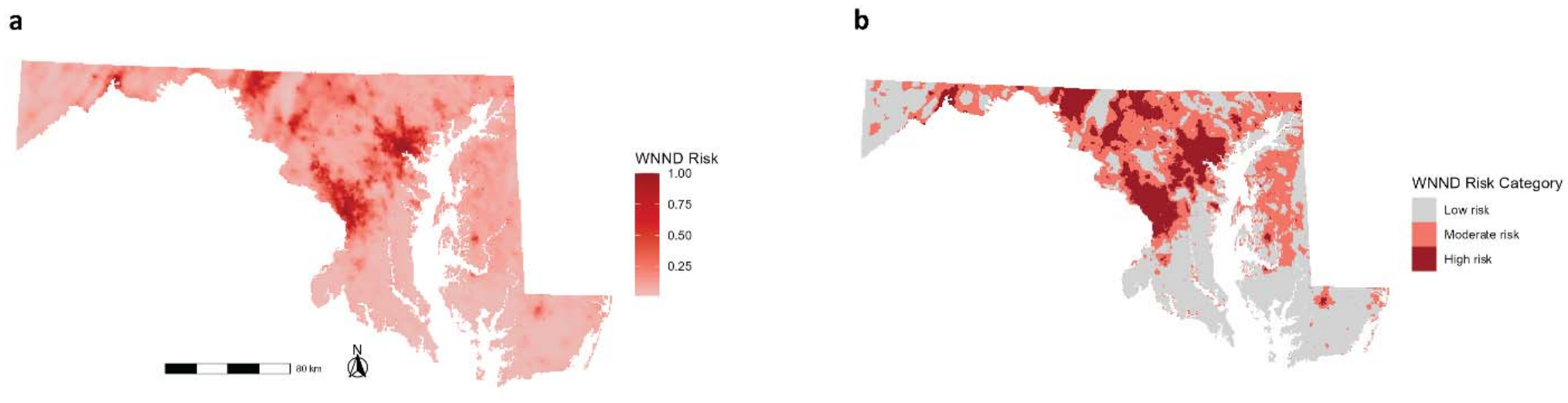
Risk map for West Nile neuroinvasive disease in Maryland/DC, 2013-2024. Panel A shows the continuous mean prediction for West Nile neuroinvasive disease risk in the study area. The color scale indicates relative suitability (cloglog) for WNND occurrence on a scale from 0 (lowest) to 1 (highest). Panel B shows the categorical risk based on three categories: low (below the minimum training presence [MTP] threshold), moderate (between MTP and 10^th^ percentile training presence threshold), and high (above the 10^th^ percentile training presence threshold). The model uncertainty is mapped in Figure S7. Alt text: A dual panel figure showing continuous and categorical maps of Maryland and Washington DC with predicted risk in red

## Discussion

Using a modeling framework that included high-resolution EHR and eco-epidemiological data, we were able to assess spatiotemporal patterns and predict areas at increased risk for WNND in Maryland and Washington DC. Given that data availability and delays can limit the real-time utility of public health WNV data [20], EHR data could be an alternative source for future analyses. This could be especially important in jurisdictions like Maryland that only report cases at the state level.

We also found that new earth observation products such as avian species abundance and age-structured population data could be helpful in predicting risk for WNND. While high-resolution climate, environmental, and population spatial data were readily available for modeling, we were unable to obtain granular vector, behavior, and comorbidity data in the study area. These data types and serological exposure data could be considered priorities for future WNND modeling studies.

There are limitations to this analysis. The EHR cohort was roughly half of the reported WNND cases in the region and is susceptible to bias. We adjusted for these factors using a modeling approach optimized for a smaller sample size and by comparing multiple methods to adjust for healthcare surveillance bias. We found that weighted background sampling improved model performance, but additional biases may exist, including using residence as a proxy for exposure. The sample size – which precluded us from evaluating year-on-year variance – and lack of granular vector data make this study a proof-of-concept framework rather than a definitive WNND risk map.

Ultimately, actionable predictions for WNND will require high-resolution clinical, public health, vector, and eco-epidemiological data. Establishing partnerships for sharing these data and recognizing the trade-offs across sources and spatiotemporal resolutions will be critical.

## Conclusion

Contemporary risk maps and spatiotemporal analyses for WNND can aid clinical awareness, preventive behaviors, and vector control. Integrating granular EHR and eco-epidemiological data into these analyses can make these tools more useful on a local level.

## Data Availability

The spatial covariate data and R scripts for the analysis are available at: https://github.com/Judson-Lab/WNV_MD_RiskMap. The patient-level data from this study contain protected health information and are restricted from public sharing.

## Acknowledgments

The authors would like to thank the Johns Hopkins University Sherrilyn and Ken Fisher Center for Environmental Infectious Diseases for their support.

## Data availability

Current contact information: Seth D. Judson, Division of Infectious Diseases, Department of Medicine, David Geffen School of Medicine at UCLA, Los Angeles, CA.

Nicole Stephan, Division of Infectious Diseases, Department of Medicine, David Geffen School of Medicine at UCLA, Los Angeles, CA.

Patrick Biché, Rollins School of Public Health at Emory University, Atlanta, GA

Paul G. Auwaerter, Sherrilyn and Ken Fisher Center for Environmental Infectious Diseases, Division of Infectious Diseases, Department of Medicine, Johns Hopkins University School of Medicine, Baltimore, MD.

David Dowdy, Department of Epidemiology, Johns Hopkins Bloomberg School of Public Health, Baltimore, MD.

