## Appendix for "Leveraging Electronic Health Data to Map West Nile Neuroinvasive Disease Risk in Maryland and Washington DC"

**Table of Contents**

**1. Temporal analysis**

*Figure S1. Tile plot of West Nile cases in cohort, 2013-2024*

**2. Spatial data**

*Figure S2. Conceptual framework for West Nile neuroinvasive disease risk*

*Table S1. Covariates for Ecological Niche Model/Risk Map*

**3. Spatial statistics**

*Figure S3. L function of West Nile neuroinvasive disease cases*

*Figure S4. Kernel density estimate of West Nile neuroinvasive disease cases*

**4. Ecological Niche Models/Risk Map**

*Table S2. Model checklist*

*Table S3. Healthcare bias correction strategies*

*Table S4. Summary of model results*

*Table S5. Covariate importance*

*Figure S6. Response curves*

*Figure S7. Model uncertainty*

**1. Temporal analysis**

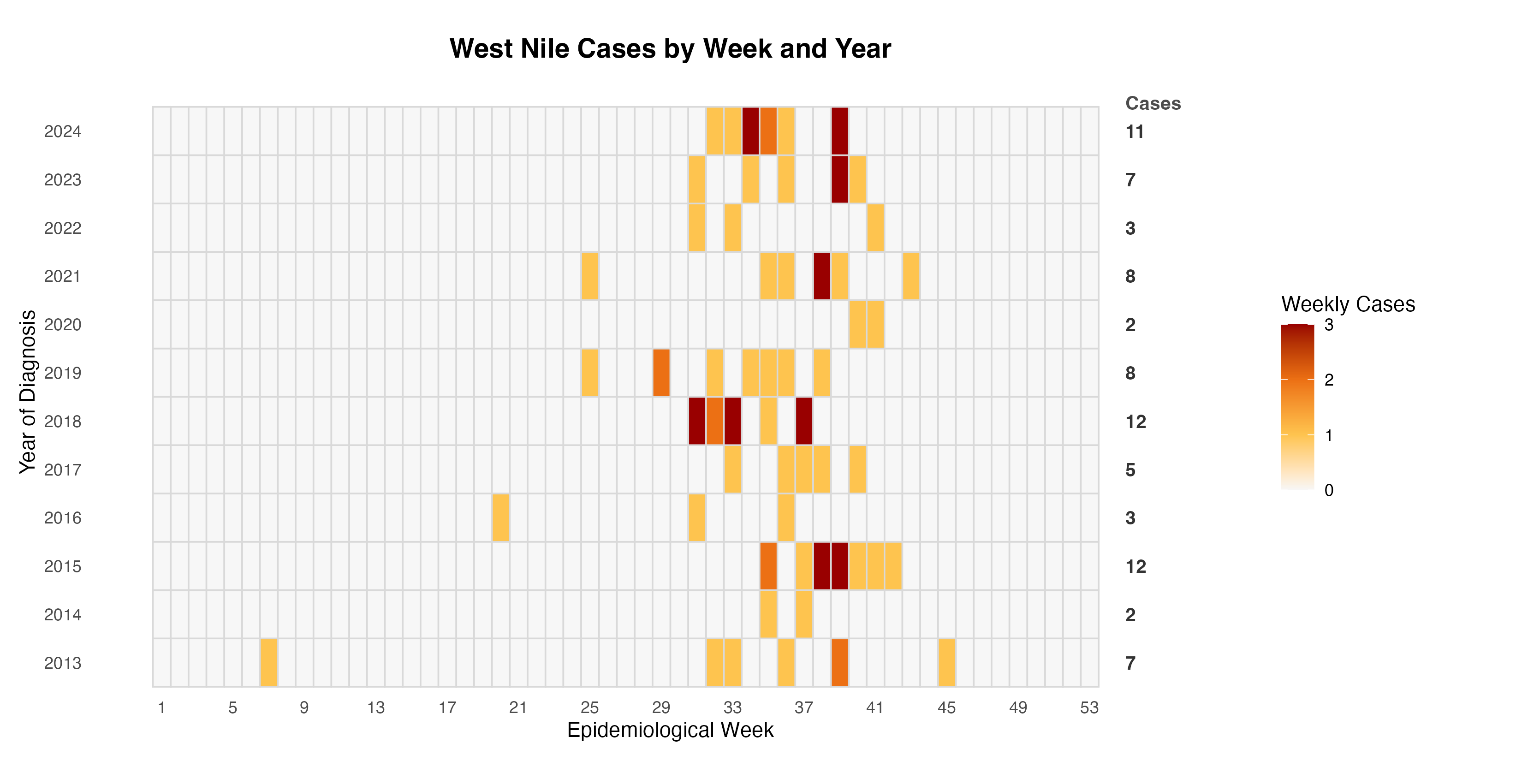

*Figure S1. Tile plot of West Nile cases in cohort, 2013-2024*

The tile plot shows the number of West Nile cases in the study cohort by epidemiological week and year from 2013-2024. The cohort included cases from the JHHS that resided in Maryland and/or Washington DC.

**2. Spatial data**

The boundaries of Maryland and Washington DC were obtained from the United States Census Bureau TIGER/Line database using the tigris package in R. These boundaries were combined to create the study boundary which was used as the reference layer for cropping and masking the other spatial layers. The WNND occurrence locations were anonymized at a 1 km scale by assigning the longitude and latitude to the geometric center of a 1 x 1 km raster within the study boundary.

The conceptual framework below was used to identify spatial covariates for the models. All potential covariates were scaled and assessed for collinearity, and covariates with a correlation coefficient >|0.7| were removed using stepped pairwise selection.

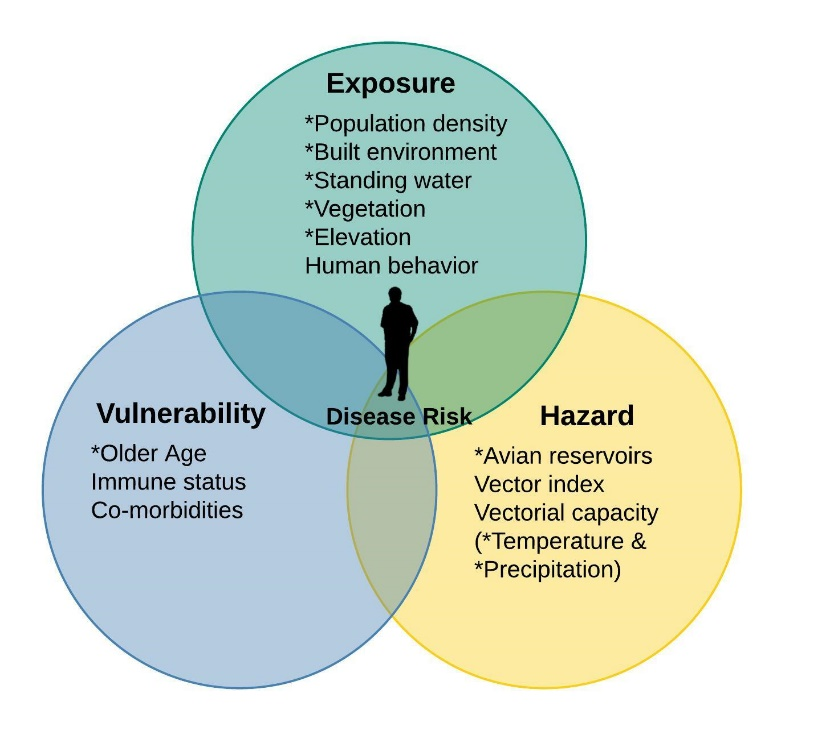

*Figure S2. Conceptual framework for West Nile neuroinvasive disease risk*

The Venn diagram shows how exposure, hazard, and vulnerability overlap to create risk for West Nile neuroinvasive disease (WNND). Covariates are listed for each component, with asterisks identifying covariates included in the models. Temperature and precipitation influence both hazard and exposure.

Because high-resolution vector data were unavailable, we used avian reservoir hosts and temperature/precipitation as covariates for hazard. We also considered existing *Culex* habitat suitability predictions, but these had discontinuities in the study region. For avian reservoir abundance, we selected the relative abundance of American robins as these have been identified as primary reservoir hosts in the Mid-Atlantic. We compared mean abundance annually vs June (peak *Culex* feeding on robins) and August (pre-peak human WNV transmission). The mean relative abundance in June performed best and was kept for the final model.

We used constrained population density of individuals age 60 and older as a covariate for both vulnerability and exposure. Because population density was collinear with built environment and impervious surface ratio, constrained population density was selected to capture both demographic vulnerability and structures.

*Table S1. Covariates for Ecological Niche Model/Risk Map*

| **Covariate** | **Download date** | **Data source version** | **Spatial resolution** | **Temporal resolution** | **Extraction Method** | **Citation** |
| --- | --- | --- | --- | --- | --- | --- |
| **American Robin Abundance** | 9/17/2026 | June median relative abundance | 3km | 2023 | Median abundance rasters for all weeks in June were exported from the eBird database. The rasters were stacked in R using the terra package and the median of all weeks was calculated for use in modeling. | eBird. 2021. eBird: An online database of bird distribution and abundance [web application]. eBird, Cornell Lab of Ornithology, Ithaca, New York. Available: http://www.ebird.org. (Accessed: 9/17/2026). |
| **NDWI** | 9/24/2026 | Landsat Collection 2 Tier 1 Level 2 annual composite | 1km | 2013-2024 (averaged) | NDWI data was averaged across the study period and exported as a GEOTIFF from Google Earth Engine | Landsat Collection 2 Tier 1 Level 2 Annual NDWI Composite courtesy of the U.S. Geological Survey |
| **Bioclimatic variables** |  | CHELSA-bioclim v2.1 | 30 arc | 1981-2010 | Bioclimatic variables were obtained using the Rchelsa package We excluded variables with known discontinuities (bio8, bio9, bio18, bio19) (Booth, 2022, Judson et al., 2024) and composite variables (bio2, bio3). | Brun, P., Zimmermann, N. E., Hari, C., Pellissier, L., Karger, D. N. (2022). CHELSA-BIOCLIM+ A novel set of global climate-related predictors at kilometre-resolution. EnviDat. https://www.doi.org/10.16904/envidat.332. |
| **Elevation** |  | WorldClim Shuttle Radar Topography (SRTM) | 30 arc |  | Elevation data was extracted using the geodata package. | Fick, S.E. and R.J. Hijmans, 2017. WorldClim 2: new 1km spatial resolution climate surfaces for global land areas. [International Journal of Climatology 37 (12): 4302-4315](https://rmets.onlinelibrary.wiley.com/doi/abs/10.1002/joc.5086) |
| **NDVI** | 9/16/2026 | MOD13A3 V6.1 | 1 km | 2013-2024 (averaged) | NDVI data was averaged across the study period and exported as a GEOTIFF from Google Earth Engine. The cropped and masked raster was used to create a spatial template to ensure all covariates shared the same extent, resolution, and alignment. | Didan, K. (2021). MODIS/Terra Vegetation Indices Monthly L3 Global 1km SIN Grid V061 [Data set]. NASA Land Processes Distributed Active Archive Center. https://doi.org/10.5067/MODIS/MOD13A3.061 |
| **Population density, age 60 and above** | 9/11/2026 | WorldPop age-structured, constrained population density | 1 km | 2020 | Population density rasters for age cohorts over 60 (ages 60-80+) were downloaded and summed using the wpgpDownloadR package. | WorldPop (www.worldpop.org - School of Geography and Environmental Science, University of Southampton (2018). Global High Resolution Population Denominators Project <https://dx.doi.org/10.5258/SOTON/WP00675>  Linard, C., Gilbert, M., Snow, R.W., Noor, A.M. and Tatem, A.J., 2012, Population distribution, settlement patterns and accessibility across Africa in 2010, PLoS ONE, 7(2): e31743. |
| **Built-up surface area** | 9/16/2026 | GHSL: Global built-up surface 1975-2030 (P2023A) | 1 km | 2013-2024 (averaged) | Built-up surface area data from 2010, 2015, 2020, and 2025 were averaged and exported as a GEOTIFF using Google Earth Engine. | Dataset : Pesaresi, Martino; Politis, Panagiotis (2023): GHS-BUILT-S R2023A - GHS built-up surface grid, derived from Sentinel2 composite and Landsat, multitemporal (1975-2030). European Commission, Joint Research Centre (JRC). [PID: http://data.europa.eu/89h/9f06f36f-4b11-47ec-abb0-4f8b7b1d72ea](http://data.europa.eu/89h/9f06f36f-4b11-47ec-abb0-4f8b7b1d72ea) [doi:10.2905/9F06F36F-4B11-47EC-ABB0-4F8B7B1D72EA](https://doi.org/10.2905/9F06F36F-4B11-47EC-ABB0-4F8B7B1D72EA) |
| **Impervious surface ratio** | 9/23/2026 | National Land Cover Database (NLCD) 2019 Impervious Products | 30m | 2019 | Impervious surface data was for the lower 48 conterminous United States was downloaded from the USGS ScienceBased Catalog. | Dewitz, J., and U.S. Geological Survey, 2021, National Land Cover Database (NLCD) 2019 Products (ver. 3.0, February 2024): U.S. Geological Survey data release, https://doi.org/10.5066/P9KZCM54. |
| **Travel time to healthcare facilities** | 9/28/2026 | Malaria Atlas Project Accessibility to Healthcare | 1 km | 2019 | Travel time to the nearest healthcare facility or clinic was exported as a GEOTIFF from Google Earth Engine. | D.J. Weiss, A. Nelson, C.A. Vargas-Ruiz, K. Gligorić, S. Bavadekar, E. Gabrilovich, A. Bertozzi-Villa, J. Rozier, H.S. Gibson, T. Shekel, C. Kamath, A. Lieber, K. Schulman, Y. Shao, V. Qarkaxhija, A.K. Nandi, S.H. Keddie, S. Rumisha, E. Cameron, K.E. Battle, S. Bhatt, P.W. Gething. Global maps of travel time to healthcare facilities. Nature Medicine (2020). |

**3. Spatial statistics**

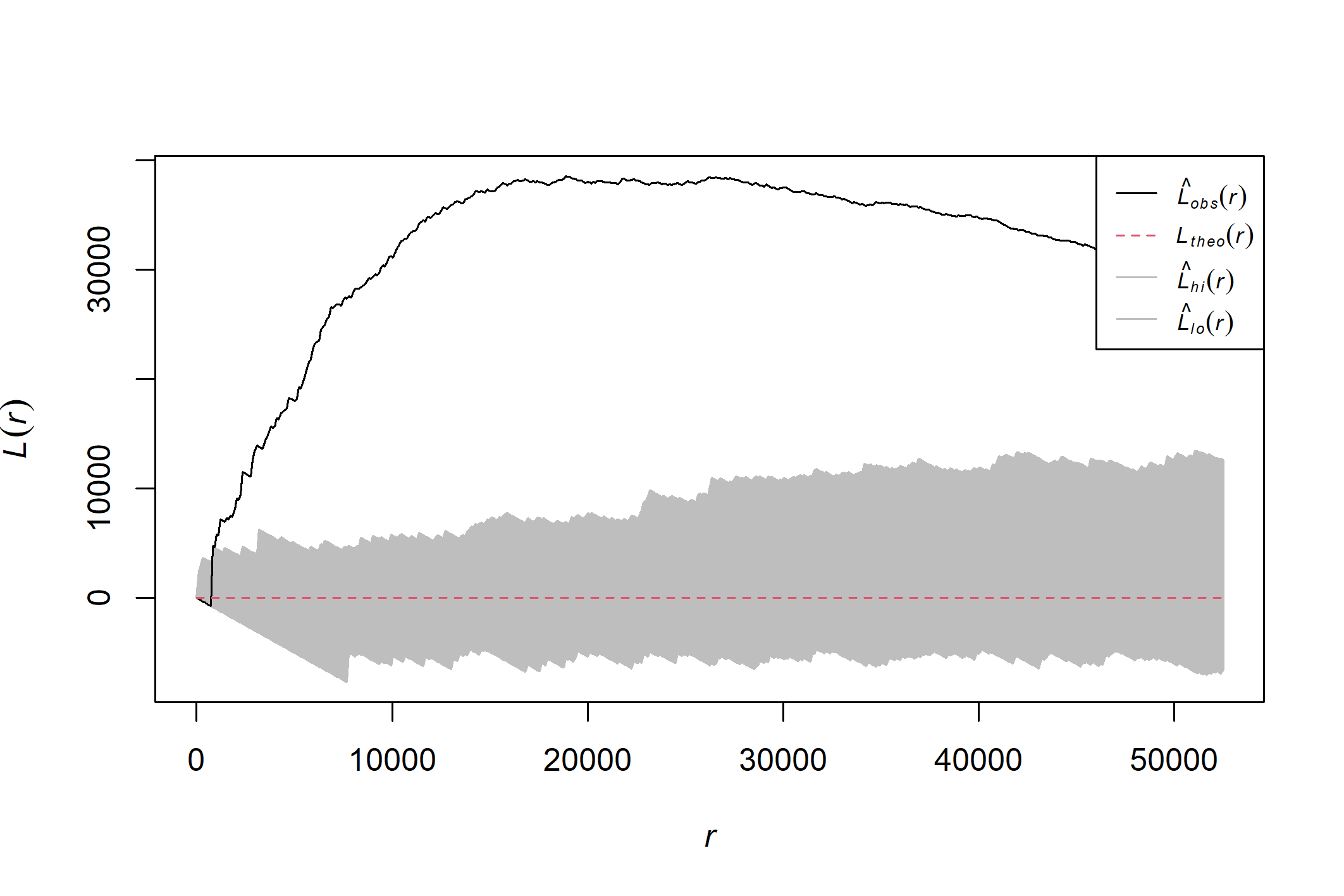

*Figure S3. L function of West Nile neuroinvasive disease cases*

Plot of Ripley’s L-r function calculated with 999 simulations and a 95% Monte Carlo envelope for the 48 training occurrence points used in the ecological niche model. The maximum distance of case clustering occurred at 18867.4 meters.

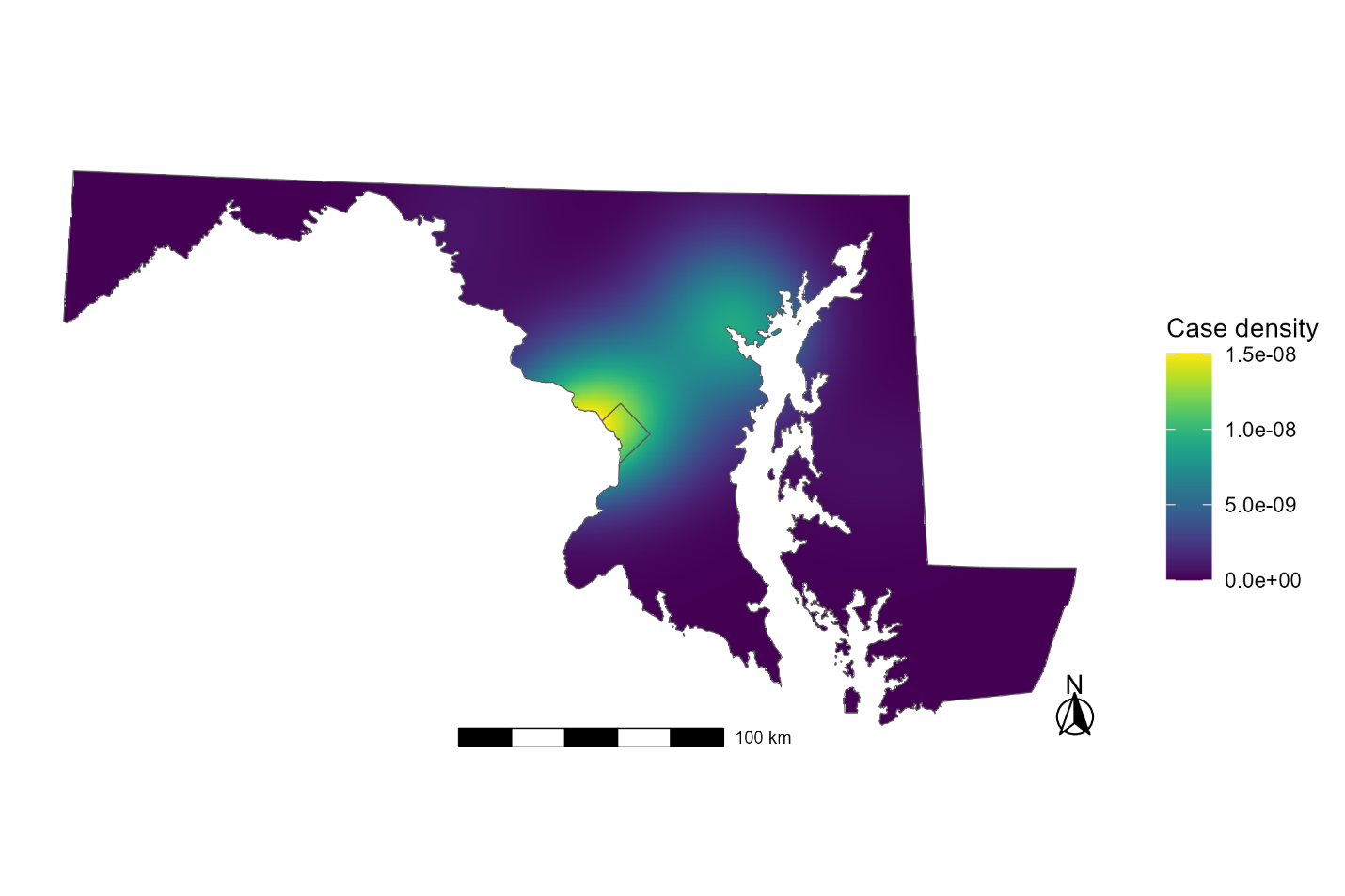

*Figure S4. Kernel density estimate of West Nile neuroinvasive disease cases*

Map of kernel density estimation for 48 training occurrence points used in the ecological niche model. Bandwidth was selected based on the distance of maximum clustering in the L-r function and was set to 19000 meters.

**5. Ecological Niche Models/Risk Map**

The table below is based on the checklist from:

Feng, X., Park, D.S., Walker, C. et al. A checklist for maximizing reproducibility of ecological niche models. Nat Ecol Evol 3, 1382–1395 (2019). https://doi.org/10.1038/s41559-019-0972-5

*Table S2. Model checklist*

| Workflow | Category | What to report | Your method | Your rationale |
| --- | --- | --- | --- | --- |
| (A) Obtaining and processing occurrence data | metadata | (A1) source of occurrence data | WNND cases were extracted from the Johns Hopkins Health System electronic medical record system. |  |
|  |  | (A2) download date; version of data source | April 24, 2025 |  |
|  |  | (A3) basis of records | All WNND patients identified using ICD-10 codes and/or laboratory results for WNV and chart review to assess for WNND using the CDC’s WNND case definition. All patients were at least 18 years old. | Please see the following publication for additional details:  Judson SD, Auwaerter P, Dowdy D. West Nile Morbidity and Mortality in a Mid-Atlantic Health Care System, 2013–2024. 2026. doi:10.4269/ajtmh.26-0008 |
|  |  | (A4) spatial extent | Maryland/DC (TIGRIS/Census boundaries) |  |
|  |  | (A5) temporal range | 2013-2024 |  |
|  | processing | (A6-1) duplicate coordinates | Duplicate coordinates and coordinates in the same cell were removed from the final list of occurrences, reducing the number of cases from 65 to 62. 1 case was excluded from training due to missing environmental values. |  |
|  |  | (A6-2) spatial/environmental outlier; error | Coordinates were mapped and plotted to ensure they were within Maryland/DC’s boundaries. |  |
|  |  | (A6-3) spatial/coordinate uncertainty | Coordinates were reported to at least six decimal places. |  |
|  |  | (A7-1) sampling bias | We attempted to address sampling bias using three methods. These methods were chosen over a spatial thinning approach to retain all valid occurrence points.  **1. Kernel-density background selection:** The kernel-density of case locations was used to weight background point selection, so the background points would reflect the spatial structure of sampling effort. We used Ripley’s L function to estimate the maximal distance of case clustering at 19km which was used as the bandwidth to produce the kernel density estimate.  **2. Bias raster background selection**: We weighed background point selection by creating a raster based on each cell’s distance to a Johns Hopkins hospital location. These hospitals included: Johns Hopkins Bayview Medical Center, Johns Hopkins Hospital, Howard County General Hospital, Suburban Hospital, and Sibley Hospital. The distance from each cell was inverted to associate small distances with high levels of surveillance. We also ran a version of this sampling bias using travel time to healthcare acquired from the Malaria Atlas Project. The distance was similarly inverted so lower travel of times were associated with higher levels surveillance.  **3. Adjustment for observer bias:** We included a raster of travel time to healthcare facilities in 2019 from the Malaria Atlas Project as a proxy for observer bias during model fitting. After modeling, the value of this variable was set to 0 when creating prediction maps. This method allowed us to estimate the prediction of WNND if travel time to healthcare was uniform across all cells.  We also included results for a model that did not correct for sampling bias. For this model, we randomly selected background points. | Balej, P., Moudrý, V., Prajzlerová, D., Gábor, L., Sillero, N., Rocchini, D. and Šímová, P. (2025), Species-observer link and kernel density estimation of background points allow for sampling bias correction in bird species distribution models. Ecography, 2025: e08202. <https://doi.org/10.1002/ecog.08202>  Inman, R., J. Franklin, T. Esque, and K. Nussear. 2021. Comparing sample bias correction methods for species distribution modelling using virtual species. *Ecosphere* 12(3):e03422. [10.1002/ecs2.3422](https://doi.org/10.1002/ecs2.3422)  Balej, P., Moudrý, V., Prajzlerová, D., Gábor, L., Sillero, N., Rocchini, D. and Šímová, P. (2025), Species-observer link and kernel density estimation of background points allow for sampling bias correction in bird species distribution models. Ecography, 2025: e08202. <https://doi.org/10.1002/ecog.08202>  Franklin, J. (2023). Species distribution modelling supports the study of past, present and future biogeographies. *Journal of Biogeography*, *50*(9), 1533-1545.  Phillips, S. J., Dudík, M., Elith, J., Graham, C. H., Lehmann, A., Leathwick, J., & Ferrier, S. (2009). Sample selection bias and presence‐only distribution models: implications for background and pseudo‐absence data. *Ecological applications*, *19*(1), 181-197.  Warton, D. I., Renner, I. W., & Ramp, D. (2013). Model-based control of observer bias for the analysis of presence-only data in ecology. *PloS one*, *8*(11), e79168.  Weiss, D.J., Nelson, A., Vargas-Ruiz, C.A. *et al.* Global maps of travel time to healthcare facilities. *Nat Med* **26**, 1835–1838 (2020). https://doi.org/10.1038/s41591-020-1059-1 |
|  |  | (A7-2) spatial autocorrelation | To account for spatial autocorrelation, spatial blocks were used to partition the occurrence and background data into four geographically independent folds. | Kass, J. M., Muscarella, R., Galante, P. J., Bohl, C. L., Pinilla‐Buitrago, G. E., Boria, R. A., ... & Anderson, R. P. (2021). ENMeval 2.0: Redesigned for customizable and reproducible modelling of species’ niches and distributions. *Methods in Ecology and Evolution*, *12*(9), 1602-1608. |
| (B) Obtaining and processing environmental data | metadata & processing | (B1) source | See table S1 above |  |
|  |  | (B2) download date; version of data source | See table S1 above |  |
|  |  | (B3) spatial resolution | See table S1 above |  |
|  |  | (B4) temporal range | See table S1 above |  |
| (C) Model calibration | data input | (C1) modelling domain | Maryland/DC |  |
|  |  | (C2) number of background data | 10,000 | 10,000 background points have been shown to produce the most accurate predictive models using the Maxent algorithm.  Barbet-Massin, M., Jiguet, F., Albert, C.H. and Thuiller, W. (2012), Selecting pseudo-absences for species distribution models: how, where and how many?. Methods in Ecology and Evolution, 3: 327-338. <https://doi.org/10.1111/j.2041-210X.2011.00172.x>  Hysen, L., Nayeri, D., Cushman, S., & Wan, H. Y. (2022). Background sampling for multi-scale ensemble habitat selection modelling: Does the number of points matter?. *Ecological Informatics*, *72*, 101914.  Phillips SJ, Dudík M, Elith J, Graham CH, Lehmann A, Leathwick J, Ferrier S. Sample selection bias and presence-only distribution models: implications for background and pseudo-absence data. Ecol Appl. 2009 Jan;19(1):181-97. doi: 10.1890/07-2153.1. PMID: 19323182. |
|  |  | (C3) sampling method for background data | See A7-1 |  |
|  |  | (C4) variable selection | We assessed collinearity and removed variables with a correlation coefficient of >0.7 using the caret package in R. Bioclimatic variables 8, 9, 18, and 19 from CHELSA- Bioclim were excluded due to issues with discontinuities and composite variables (bio2, bio3). | Booth TH. Checking bioclimatic variables that combine temperature and precipitation data before their use in species distribution models. Austral Ecology. 2022;47: 1506–1514. |
|  | algorithm | (C5) name | Maxent |  |
|  |  | (C6) version of algorithm and software | ENMeval version 2.0.5 in R version 4.5.2 |  |
|  |  | (C7) parameterization | Spatial block partitioning using hierarchical checkerboards and an aggregation factor of (5,6). Regularization multipliers ranged from 0.5 – 5 in 0.5 increments. We only included the linear feature class to avoid overfitting.  The optimal parameters were chosen using the ENMevaluate function. | Model tuning tested varying complexity settings (i.e., feature class options and regularization multipliers) and cross-validation techniques to identify the best performing model.  Kass, J. M., Muscarella, R., Galante, P. J., Bohl, C. L., Pinilla‐Buitrago, G. E., Boria, R. A., ... & Anderson, R. P. (2021). ENMeval 2.0: Redesigned for customizable and reproducible modelling of species’ niches and distributions. *Methods in Ecology and Evolution*, *12*(9), 1602-1608.  Merow, C., Smith, M.J. and Silander, J.A., Jr (2013), A practical guide to MaxEnt for modelling species' distributions: what it does, and why inputs and settings matter. Ecography, 36: 1058-1069. <https://doi.org/10.1111/j.1600-0587.2013.07872.x> |
| (D) Model transfer and evaluation | evaluation | (D1) evaluation index | Continuous Boyce Index (CBI), omission rate 10 (OR10) threshold | CBI is a metric that does not require true absence data and is less impacted by background point selection.  OR10 thresholds can assess model overfitting using by comparing omission rates across validation folds and between testing and training data.  Hirzel AH, Le Lay G, Helfer V, Randin C, Guisan A, 2006. Evaluating the ability of habitat suitability models to predict species presences. Ecol Model 199: 142–152.  Whitford, A. M., Shipley, B. R., & McGuire, J. L. (2024). The influence of the number and distribution of background points in presence-background species distribution models. *Ecological Modelling*, *488*, 110604.  Wang, J. G., Wu, J. W., & Li, W. J. (2025). Ecological Niche Changes and Risk Regionalization of the Invasive Plant *Praxelis clematidea*. *Ecology and evolution*, *15*(6), e71546. https://doi.org/10.1002/ece3.71546 |
|  |  | (D2) threshold for evaluation index | In addition to evaluating the model using the CBI and OR10, we assessed the sensitivity of the minimum training presence (MTP), OR10, and maximum sensitivity and specificity (maxSSS) on the test occurrence data. |  |
|  |  | (D3) dataset used to evaluate models | All occurrence data from 2023-2024 was excluded from training the model and used for testing and evaluation (n=13). |  |
|  | output | (D4) format/transformation | Complimentary log-log (cloglog) |  |
|  |  | (D5) threshold | We produced a cloglog, continuous suitability map (range: 0-1) and a categorical suitability map using MTP and OR10 values. Suitability values less than the MTP threshold were categorized as low suitability, values between the MTP and OR10 thresholds were categorized as moderate suitability, and values greater than the OR10 threshold were categorized as high suitability. | Acharya, B. K., Cao, C., Xu, M., Khanal, L., Naeem, S., & Pandit, S. (2018). Present and Future of Dengue Fever in Nepal: Mapping Climatic Suitability by Ecological Niche Model. International Journal of Environmental Research and Public Health, 15(2), 187. https://doi.org/10.3390/ijerph15020187 |
|  | extrapolation | (D6) novelty of projected environments compared with training environments | NA | Testing data was assessed using the same training environment. |
|  |  | (D7) collinearity shift between training and projected environments | NA |  |
|  |  | (D8) extrapolation strategy | NA |  |
|  | metadata | (D9) source | See B1 |  |
|  |  | (D10) download date; version of data source | See B2 |  |
|  |  | (D11) spatial resolution | See B3 |  |
|  |  | (D12) temporal range | See B4 |  |

*Table S3. Healthcare bias correction strategies*

| **Bias correction strategy** | **Description** | **Method** | **Citations** |
| --- | --- | --- | --- |
| Kernel-density background selection | Background points are selected using a kernel density surface from occurrences. This method attempts to select background points that share the same spatial bias as the presence data and avoid modeling surveillance effort rather than the probability of occurrence. In addition, all occurrence locations are retained. | Using the spatstat package and Ripley’s L function, we calculated the maximal distance of case clustering at 19 km and used this distance as the bandwidth when estimating the kernel density of cases. The resulting kernel density surface was converted to a raster and normalized, and then used to weight background points. | Balej, P., Moudrý, V., Prajzlerová, D., Gábor, L., Sillero, N., Rocchini, D. and Šímová, P. (2025), Species-observer link and kernel density estimation of background points allow for sampling bias correction in bird species distribution models. Ecography, 2025: e08202. <https://doi.org/10.1002/ecog.08202>  Inman, R., J. Franklin, T. Esque, and K. Nussear. 2021. Comparing sample bias correction methods for species distribution modelling using virtual species. *Ecosphere* 12(3):e03422. [10.1002/ecs2.3422](https://doi.org/10.1002/ecs2.3422)  Tong R, Yesson C, Yu J, Luo Y and Zhang L (2023) Key factors for species distribution modelling in benthic marine environments. Front. Mar. Sci. 10:1222382. doi: 10.3389/fmars.2023.1222382  Phillips et al. 2009. Ecological Applications 19(1):181-197 for details). |
| Bias raster background selection | Background points are weighted using a bias file that represents surveillance effort, and as such, the background points reflect the spatial structure of sampling effort. | We created a bias raster based on the distance to Johns Hopkins Hospitals, as all occurrences were reported within this health system. We mapped the coordinates of Johns Hopkins hospitals within the study area and created a raster of distance to the hospitals using the terra package. To represent sampling effort, we took the inverse of the distance raster so areas closer to the hospitals were assigned higher values, representing greater surveillance effort. The resulting raster was used to weight background points. | Fourcade, Y., Engler, J. O., Rödder, D., & Secondi, J. (2014). Mapping species distributions with MAXENT using a geographically biased sample of presence data: a performance assessment of methods for correcting sampling bias. PloS one, 9(5), e97122. <https://doi.org/10.1371/journal.pone.0097122>  Phillips, S. J., Dudík, M., Elith, J., Graham, C. H., Lehmann, A., Leathwick, J., & Ferrier, S. (2009). Sample selection bias and presence‐only distribution models: implications for background and pseudo‐absence data. Ecological applications, 19(1), 181-197. |
| Adjustment for observation bias | Covariates related to sampling effort are included in model fitting and set to a constant across the study area prior to mapping predictions. This method attempts to standardized observer bias across all grid cells. | We exported raster of travel time to healthcare facilities in 2019 from the Malaria Atlas Project in Google Earth Engine. This raster was included as a covariate in the environmental stack while fitting the model. Before mapping the predictions, we set the value of the covariate to 0. The resulting predictions could be interpreted as the probability of occurrence if all cells shared the same travel time to healthcare facilities, and therefore, similar sampling effort. | Warton, D. I., Renner, I. W., & Ramp, D. (2013). Model-based control of observer bias for the analysis of presence-only data in ecology. PloS one, 8(11), e79168.  Inman, R., Franklin, J., Esque, T., & Nussear, K. (2021). Comparing sample bias correction methods for species distribution modeling using virtual species. Ecosphere, 12(3), e03422.  Chauvier, Y., Zimmermann, N. E., Poggiato, G., Bystrova, D., Brun, P., & Thuiller, W. (2021). Novel methods to correct for observer and sampling bias in presence-only species distribution models. Global Ecology and Biogeography, 30, 1–14.  Weiss, D.J., Nelson, A., Vargas-Ruiz, C.A. et al. Global maps of travel time to healthcare facilities. Nat Med **26**, 1835–1838 (2020). https://doi.org/10.1038/s41591-020-1059-1 |

*Table S4. Summary of model results*

| **Bias correction strategy** | **Model tuning parameters** | **CBI -**  **training data** | **CBI –**  **test data** | **OR10 –**  **training data** | **OR10 –**  **test data** |
| --- | --- | --- | --- | --- | --- |
| Kernel-density background selection | L 3.0 | 0.93 | 0.82 | 0.23 | 0.15 |
| Bias raster background selection*** | L 1.0 | 0.91 | 0.81 | 0.17 | 0.15 |
| Adjustment for observation bias | L 4.5 | 0.91 | 0.68 | 0.14 | 0.15 |
| Random background point selection (no bias correction method) | L 2.5 | 0.85 | 0.67 | 0.20 | 0.15 |

CBI and OR10 values in the training dataset (n = 48, years: 2013-2022) and testing dataset (n = 13, years: 2023-2024) across all bias correction strategies.

*** denotes the optimal model reported in the manuscript and appendix model results.

*Table S5. Covariate importance*

| **Covariate** | **Permutation importance (%)** | **Standard deviation (%)** |
| --- | --- | --- |
| American robin abundance | 67.72 | 17.68 |
| Population density over 60 | 19.15 | 7.47 |
| NDWI | 8.28 | 11.29 |
| Annual precipitation | 4.83 | 6.33 |
| Temperature seasonality | 0.00 | 0.00 |

Variable permutation importance and standard deviation for the optimal model (bias raster background selection strategy) calculated using the VarImp function in the SDMtune package.

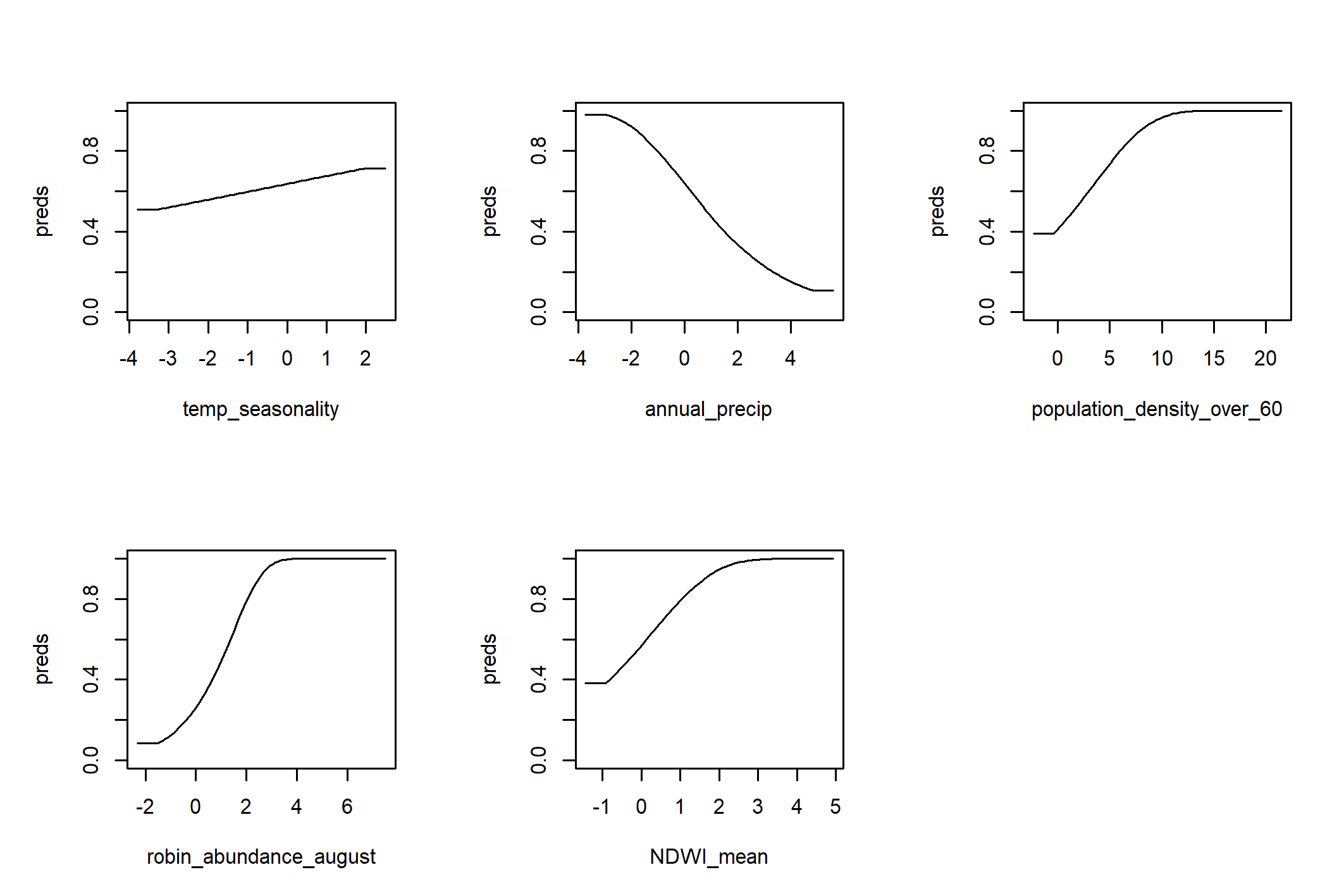

*Fig. S6. Response curves*

Complementary log-log (cloglog) response curves showing the relationship between modeled covariates and probability of WNND occurrence under the optimal model (bias raster background selection strategy).

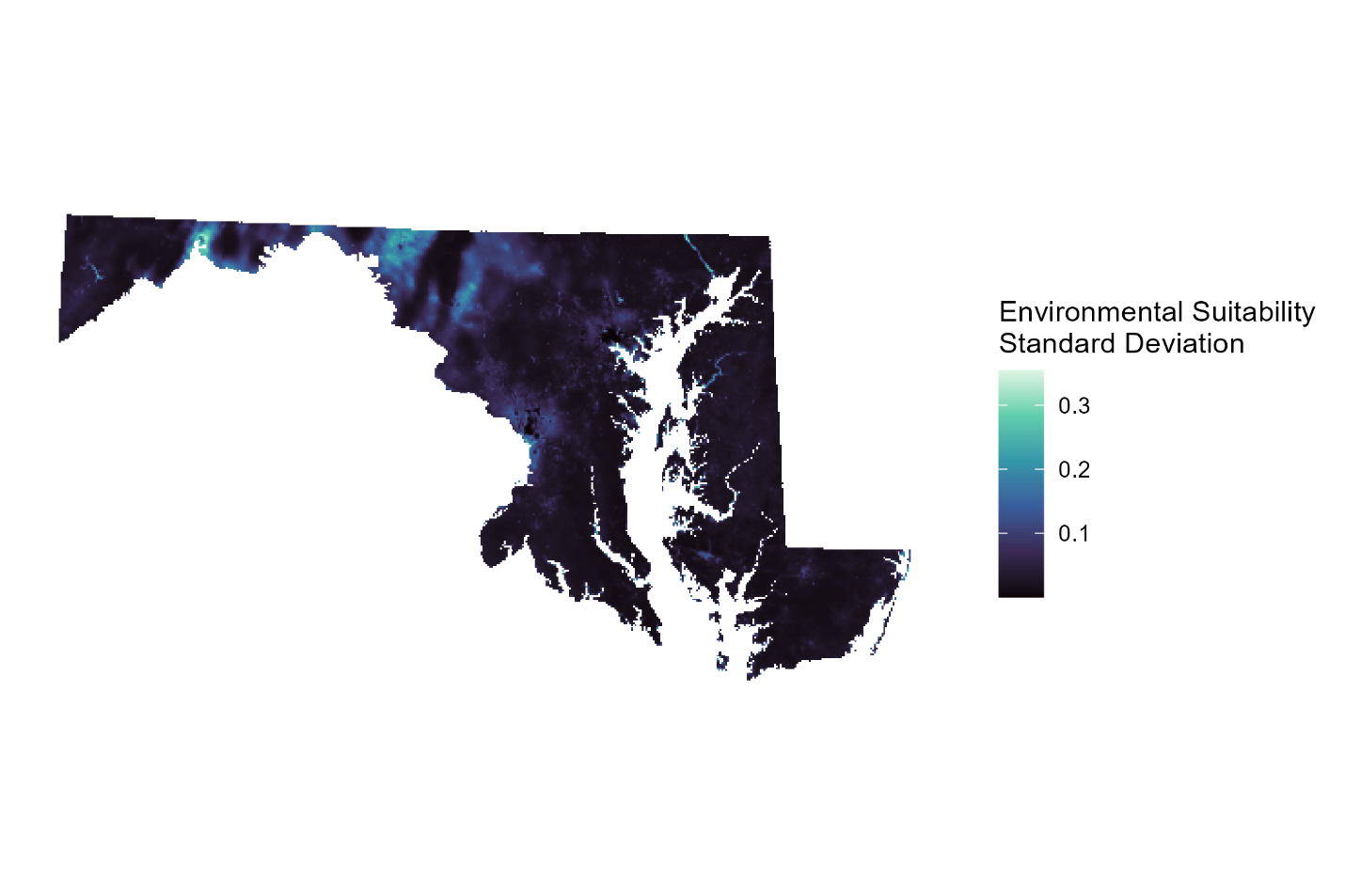

*Fig. S7. Model uncertainty*

Standard deviation of WNND risk in Maryland/DC produced by the optimal model (bias raster background selection strategy).
